# Identifying and representing the Age-Friendly 4Ms in nursing home care-team messages with agentic ontology engineering and self-trained entity recognition

**DOI:** 10.64898/2026.12.04.26369704

**Authors:** Philip Amewudah, Mihail Popescu, Kimberly R. Powell

**Affiliations:** Institute for Data Science and Informatics, University of Missouri, Columbia, Missouri, USA; Department of Biomedical Informatics, Biostatistics and Medical Epidemiology, School of Medicine, University of Missouri, Columbia, Missouri, USA; Sinclair School of Nursing, University of Missouri, Columbia, Missouri, USA

**Keywords:** Biological Ontologies, Natural Language Processing, Large Language Models, Nursing Homes, Text Messaging

## Abstract

**Objective:** To build an ontology of the Age-Friendly 4Ms (Medication, Mentation, Mobility, What Matters) from nursing-home care-team messages with an agentic, gated workflow, and to evaluate it directly and through the entity recognition task it supports.

**Materials and Methods:** We used 1,169 expert-annotated messages (948 spans), 29,193 unlabelled messages and 3,686 survey notes. A BioClinicalBERT encoder extracted 4M terms from unlabelled messages. LLM agents mapped the terms to UMLS, typed and placed them and proposed relations behind review gates, and the OWL 2 ontology was checked with HermiT, OBO-style rules and competency questions. Two local LLMs stood in for experts. For task-based evaluation, the ontology’s concepts joined a lexicon in filtering the silver labels that retrain the encoder, and comparison models isolated its effect on locked-test F1.

**Results:** The ontology (768 concepts, 202 relations) was consistent, terminology-aligned and answered all 14 competency questions, but audited mapping accuracy was 0.71 against a 0.90 target and 61% of concepts sat directly under their type. As a silver filter, it raised strict F1 from 0.562 (lexicon alone) to 0.584 with the round 1 model as teacher, but not with the initial teacher (0.544 vs 0.548). Two self-training rounds raised strict F1 from 0.506 to 0.584 without new annotation, mainly through the improved teacher.

**Discussion:** Task-based evaluation showed the agent-built concept layer was useful despite weak direct measures, but only once the encoder’s predictions were reliable.

**Conclusion:** Agentic workflows can build a usable 4M ontology from care-team messages; expert review of mappings and structure is the main need.

## BACKGROUND AND SIGNIFICANCE

The Age-Friendly Health Systems framework asks clinicians to assess and act on four elements of older adults’ care: Medication, Mentation, Mobility and What Matters (the 4Ms).^1^ In nursing homes, much of this information never reaches a structured field. It sits in the secure messages that nurses, physicians, pharmacists and therapists exchange during the day: new confusion after a medication change, a family’s wish to avoid a hospital transfer, a near-fall in the hallway.^2^

Earlier work showed that 4M mentions in these messages can be found automatically. A fine-tuned generative model extracted 4M expressions and organized them into a 4M taxonomy,^3^ and a BioClinicalBERT tagger whose candidate spans were revised by large language models (LLMs) recognized 4M spans in the expert-annotated set used here.^4^ Spans alone, however, are hard to reuse. The same idea appears in many surface forms, drug names arrive as brands, doses and order shorthand, and a span says nothing about whether the finding was affirmed, denied or only feared. Without a shared concept layer, 4M evidence cannot be counted across residents or facilities, or linked to the terminologies that other systems use.

Ontologies supply that layer, but building one by hand is slow, and the existing 4M taxonomy is a precursor to an ontology rather than a formal, terminology-aligned one.^3^ Ontology learning from text has long aimed to automate term extraction, concept formation, taxonomy induction and relation discovery,^5^ and LLMs can now type terms, propose hierarchies and extract relations.^6,7^ Their confidence, however, is a poor guide to correctness, and an ontology built without checks easily acquires duplicates, cycles and unsatisfiable classes. Judging an automatically built ontology is itself hard: a new domain rarely has a reference ontology, and expert review is costly. Task-based evaluation, which judges an ontology by how much it helps an application, complements direct measures.^8,9^

We build a 4M ontology with gated LLM agents from the terms that an entity recognition encoder extracts from care-team messages, and evaluate it in two ways: directly, with a reasoner, OBO-style rules, competency questions and audited mapping accuracy, and through the task, by whether its concepts improve the silver labels that retrain the same encoder. Self-training can stretch a small gold set with model-labelled (silver) data,^10^ but silver labels drift unless something constrains them, and ontologies have served as such a constraint in weakly supervised clinical entity recognition.^11^ This gives the ontology a measurable job. We are not aware of previous work that builds an ontology with agents from encoder output and evaluates it by its effect on that encoder.

## OBJECTIVE

We aimed to build a 4M ontology from nursing-home care-team messages with an agentic, gated workflow, and to evaluate it directly and through 4M entity recognition. Our questions were:

1. Can an agentic, gated workflow produce a 4M ontology from message language that is logically consistent, aligned to standard terminologies and able to answer preliminary competency questions, and how accurate are its mappings without expert review?
2. In a task-based evaluation, do the ontology’s concepts, used to filter self-training silver labels, improve 4M recognition over a lexicon alone, and does the effect depend on the teacher?
3. How well does the encoder that supplies the ontology’s terms recognize 4M spans, with domain-adaptive pretraining and self-training?

## MATERIALS AND METHODS

Figure 1 gives an overview. An encoder (Figure 3) extracts 4M spans from unlabelled messages. An agentic workflow (Figure 2) builds ontology v0.1 once, from the spans extracted in round 1 of self-training. The ontology is evaluated directly and through the task: in round 2, its concepts join the lexicon that filters the silver labels which retrain the encoder, and comparison models isolate the filter’s effect.

**Figure 1.**
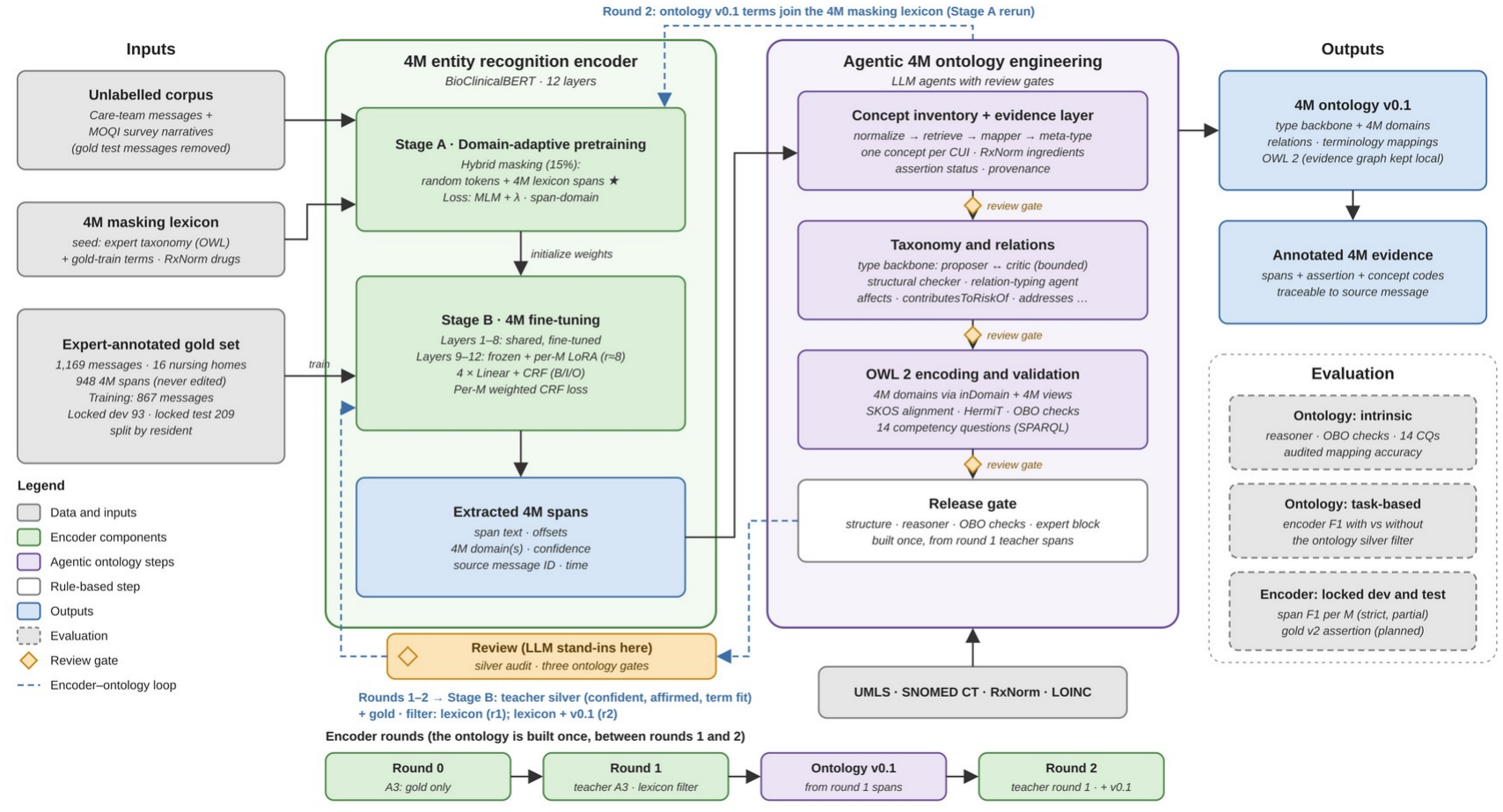
Overview of the framework: agentic 4M ontology engineering coupled with an entity recognition encoder. Care-team messages and survey narratives, a 4M masking lexicon (expert taxonomy plus automatic expansion) and an expert-annotated gold set feed a BioClinicalBERT encoder trained in two stages. In round 1, the A3 teacher labels unlabelled messages; silver that passes the lexicon filter retrains Stage B, and the same extracted spans enter an agentic ontology engineering workflow with review gates and a release gate, which builds ontology v0.1 once. In round 2, v0.1’s concepts join the silver filter and the Stage A masking lexicon, and the round 1 model is the teacher. The locked development and test sets and the expert gold set are never changed. The evaluation panel lists the ontology’s direct and task-based measures and the encoder’s.

### Data and gold standard

Messages came from a HIPAA-compliant secure messaging platform (Mediprocity) used by care teams in 16 Midwest nursing homes that took part in the Missouri Quality Initiative (MOQI), a Centers for Medicare & Medicaid Services demonstration to reduce avoidable hospitalizations.^2^ The University of Missouri Institutional Review Board approved the study (protocol #2009109). The gold standard is the expert-annotated set of 1,169 messages and 948 4M spans from our earlier study.^4^ Of these, 869 were linked to the current message export; the remaining 300, most likely from an earlier batch, were used for training only. Linked gold messages came from 47 residents, very unevenly: the largest resident contributed 139 messages and the top eight about 59%. We also used 29,193 unlabelled messages and 3,686 MOQI transfer-review survey notes, with hindsight phrases removed.

We split the linked gold by resident (test 25%, then dev 15% of the remainder), choosing among candidate folds for balance across the four Ms. Training had 867 messages (743 spans), dev 93 messages from 6 residents (64 spans) and test 209 messages from 16 residents (141 spans: Medication 44, Mentation 20, Mobility 29, What Matters 48). No resident appears in more than one split. To prevent leakage, test messages were removed from every unlabelled corpus by ID, exact text and near-duplicate matching (texts of three or more words), thread context that was a test message was blanked, and dev and test residents’ unlabelled messages were excluded from pretraining and from the silver pool. The gold spans were never edited, and the dev and test sets stayed the original expert annotations throughout.

**Table 1.** Gold standard splits and unlabelled corpora. Splits are grouped by resident; unlinked gold messages (300) are used only for training. Spans by M are given for the locked sets. Med, Medication; Ment, Mentation; Mob, Mobility; WM, What Matters; MOQI, Missouri Quality Initiative.

| Set | Messages | Residents | Spans (Med / Ment / Mob / WM) |
|---|---|---|---|
| Training gold | 867 (567 linked + 300 unlinked) | 25 | 743 |
| Development (locked) | 93 | 6 | 64 (29 / 9 / 11 / 15) |
| Test (locked) | 209 | 16 | 141 (44 / 20 / 29 / 48) |
| Unlabelled messages (export) | 29,193 | – | – |
| Silver pool, round 1 (after exclusions) | 26,098 | – | – |
| MOQI survey notes | 3,686 | – | – |

### Ontology design and workflow

**Figure 2.**
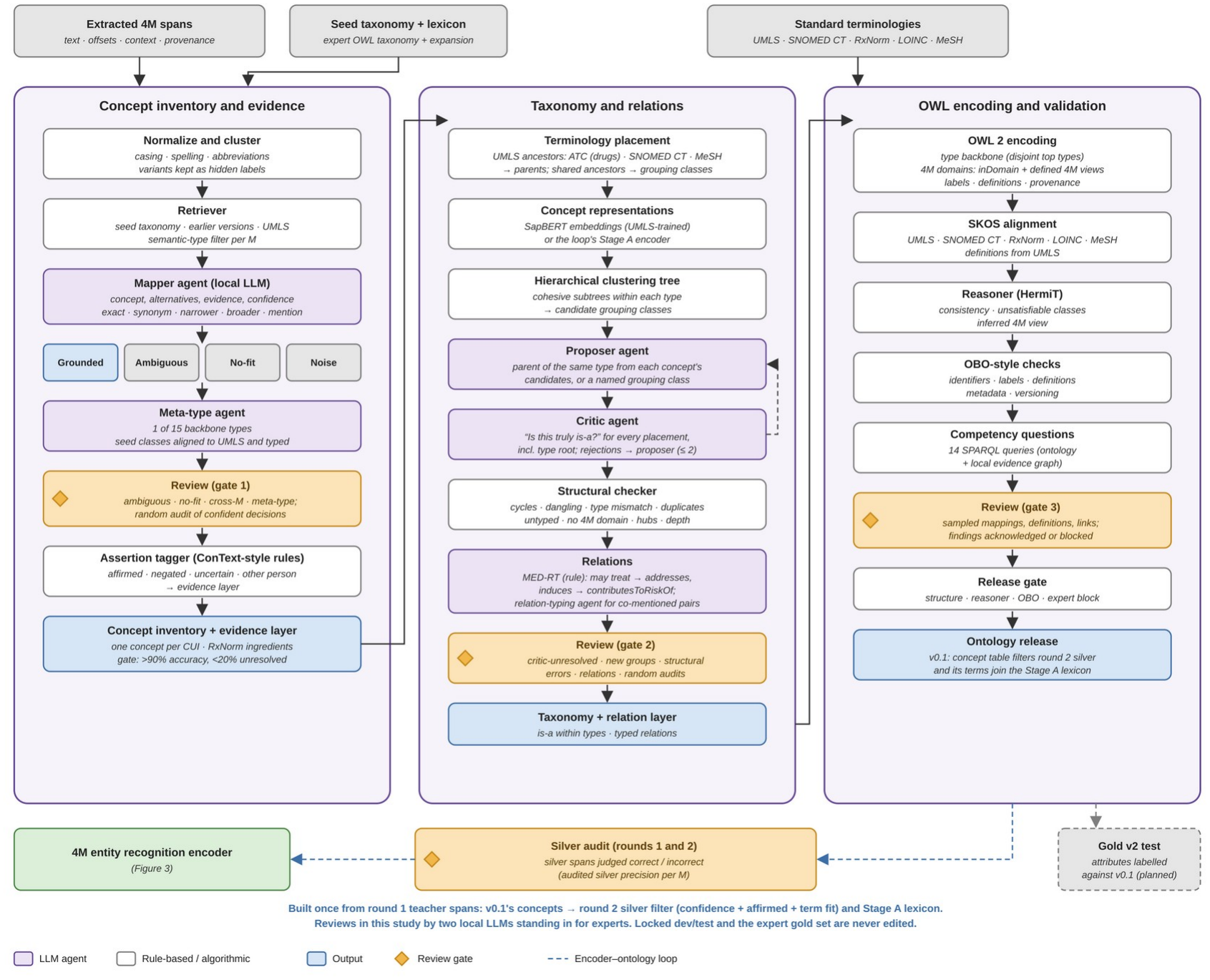
Agentic 4M ontology engineering workflow. Purple boxes are large language model agents, white boxes rule-based or algorithmic steps, amber boxes review gates and blue boxes outputs. Left: concept inventory and evidence layer. Centre: terminology placement, embedding-based clustering, a proposer and a critic in a bounded loop, structural checks and typed relations. Right: OWL 2 encoding with 4M domains as individuals and defined 4M view classes, SKOS alignment to standard terminologies, HermiT classification, OBO Foundry-style checks and 14 competency questions, followed by a release gate. The workflow ran once, on round 1’s extracted spans, and produced ontology v0.1.

#### Design

The ontology is written in OWL 2^12^ and has a type backbone: drug, medication action, clinical finding (cognitive, mood or behaviour, functional status, symptom, adverse drug effect), clinical event (fall or injury, care transition), device, care procedure (therapy or intervention, assessment), goal or preference, care planning, and person or role. Subclass relations hold only within a type, and the top types are pairwise disjoint. The four Ms are individuals of a FourMDomain class, linked to concepts by inDomain, and defined classes such as MobilityConcept ≡ Concept4M ⊓ ∃inDomain.{Mobility} give the 4M grouping after reasoning. A concept can therefore belong to several Ms. We chose this design over the Ms as superclasses because the competency questions treat the Ms as targets of relations, for example drugs that contribute to fall risk. Five object properties carry domain and range restrictions: affects, contributesToRiskOf, addresses, constrains and influencesManagementOf.

#### Concept inventory (Figure 2, left)

The inputs are the seed taxonomy’s classes and up to 200 confident span texts that the round 1 teacher extracted (see Self-training rounds) and that matched no known term. These terms are normalized and clustered. A retriever gathers candidates from the seed taxonomy and a local Unified Medical Language System (UMLS) index.^13^ A mapper labels each term as grounded, ambiguous, no fit or noise, and records the match type (exact, synonym, narrower, broader, mention). Dose, route, frequency and order words are stripped before a medication term is mapped, and RxNorm^14^ products and brands map to their ingredient. A grounding needs lexical support from the concept’s UMLS strings, otherwise it goes to review. A meta-type agent assigns one of 15 types. Grounded mappings with confidence of 0.85 or above were accepted without review except for a 20% random audit (at least 30), on which accuracy is estimated; lower-confidence, ambiguous and no-fit mappings went to review. Surface forms are kept as synonyms or mentions of their concept.

#### Structure (Figure 2, middle)

Concepts are first placed under parents that their UMLS ancestors supply (the Anatomical Therapeutic Chemical classification for drugs, SNOMED CT and MeSH otherwise). Ancestors shared by two or more unplaced concepts become grouping classes labelled from the terminology. The remaining concepts are embedded with SapBERT^15^ and clustered, and cohesive subtrees become candidate groups named by an agent. A proposer suggests a parent for each concept from terminology ancestors, embedding neighbours and class-like concepts of the same type. A critic checks every placement, including placement directly under a type, and every new group, with at most two revision rounds; cycles are prevented. Relations come first from the Medication Reference Terminology (MED-RT) in the local UMLS (may treat or may prevent → addresses; induces → contributesToRiskOf), then from a relation-typing agent for frequently co-mentioned pairs; agent relations below confidence 0.90 were asserted only if accepted at review, and excluded type pairs were blocked.

#### Validation and release (Figure 2, right)

The ontology is serialized as OWL 2 and Turtle with Owlready2,^16^ with SKOS^17^ alignments to UMLS, SNOMED CT, RxNorm, LOINC and MeSH and definitions from UMLS. It is classified with HermiT,^18^ checked against OBO Foundry-style rules,^19^ and queried with 14 preliminary competency questions^20^ written as SPARQL (Supplementary Table S1). A release gate blocks a version with structural errors, reasoner failures or OBO errors, or one blocked by a human reviewer; v0.1 passed it. Mapping accuracy, the unresolved share and meta-type agreement are reported against their targets but did not block release. Resident-level evidence stays in a local graph and is never released.

#### LLMs and reviewers

The agents ran on Qwen3 14B.^21^ Two different local LLMs, Gemma 3 12B^22^ and Llama 3.1 8B,^23^ stood in for experts at the three gates and in the silver audit. A gate decision stood only when both agreed. Otherwise a mapping was left unresolved and a placement, group or relation was rejected, and a rejected placement moved the concept directly under its type. Silver precision is the first reviewer’s judgement. All LLMs ran locally (Ollama) at temperature 0 with cached responses, so no message text left the local machine. The same workflow runs with expert reviewers.

### Encoder (term source and evaluation task)

**Figure 3.**
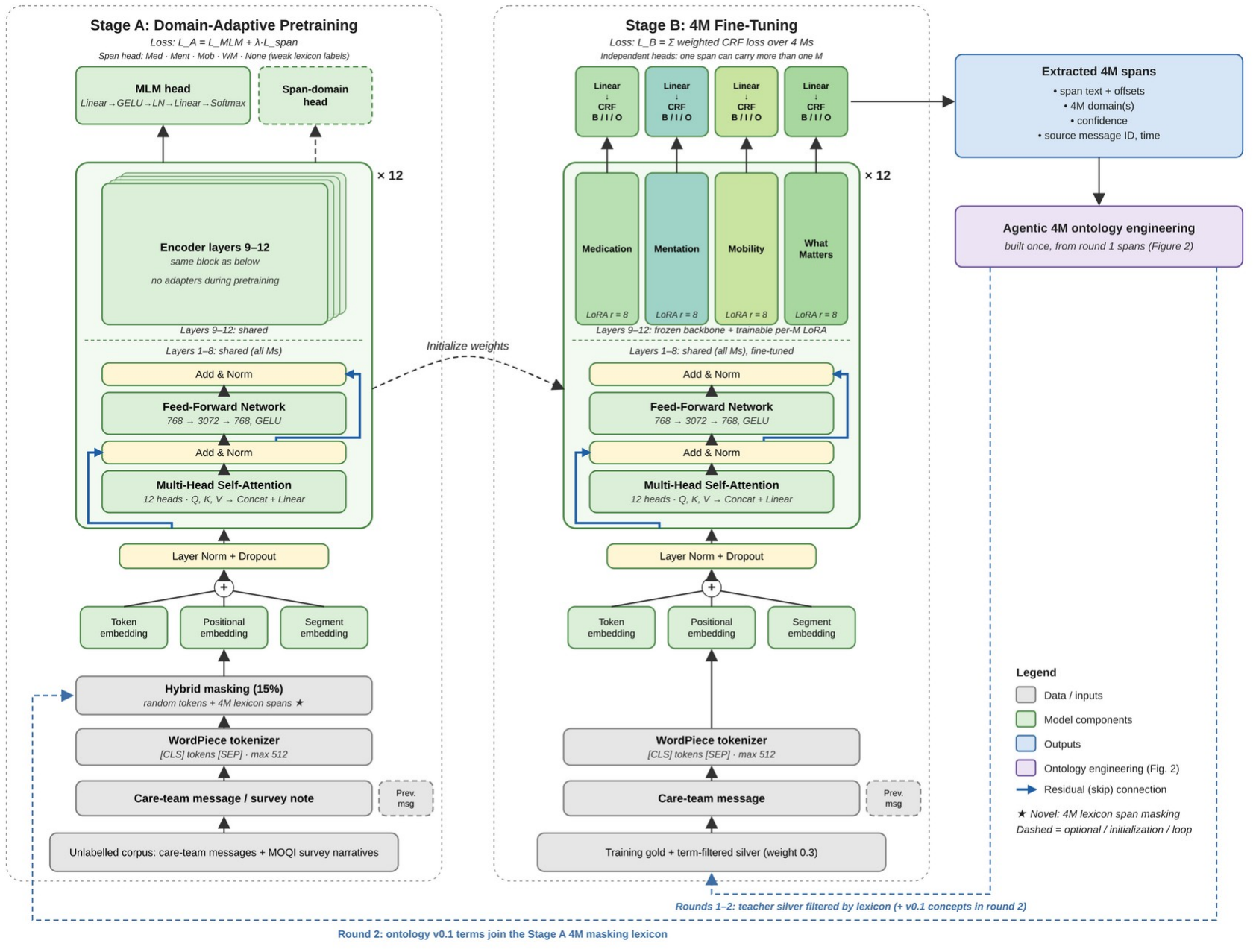
Encoder architecture. Stage A: domain-adaptive pretraining of BioClinicalBERT with hybrid masking (random tokens plus whole 4M lexicon spans) and an auxiliary span-domain head. Stage B: initialized from Stage A; layers 1–8 are fine-tuned, layers 9–12 are frozen with a low-rank adaptation (LoRA) adapter of rank 8 per M on the attention query and value projections, and four independent linear conditional random field heads tag B/I/O, so one span can carry more than one M. In rounds 1 and 2, Stage B is trained on training gold plus term-filtered silver; in round 2, ontology v0.1 terms join the Stage A masking lexicon.

The encoder (Figure 3) starts from BioClinicalBERT,^24^ a BERT model^25^ trained on clinical notes, and takes the current message with the previous message in the same thread (up to 400 characters) as a second segment.

#### Stage A, domain-adaptive pretraining.^26^

The model was further pretrained by masked language modelling on one mixed corpus: unlabelled messages, training and dev gold texts with labels removed, and survey notes. Masking combined random tokens with whole-phrase masking of 4M lexicon terms, so that a phrase such as “unsteady on feet” is predicted as a unit,^27^ and an auxiliary head predicted the M (or none) of each masked span. The seed lexicon (520 terms) was converted from the OWL version (392 classes) of the existing 4M taxonomy.^3^ Because that taxonomy lists drug classes but no drug names and was not built from message language, we added two automatic layers with no expert curation: terms harvested from training gold spans, and RxNorm drug names. Five variants were compared: no Stage A (A0), random masking only (A1), and lexicon masking with the seed lexicon (A2), seed plus gold terms (A3) and seed plus gold plus RxNorm terms (A4).

#### Stage B, fine-tuning

Layers 1–8 were fine-tuned. Layers 9–12 were frozen, with a separate LoRA adapter (rank 8) per M on the query and value projections.^28^ Four independent linear conditional random field (CRF) heads^29^ tag B/I/O for each M, so one span can belong to more than one M. Each configuration was trained with three seeds (42–44), and checkpoints were chosen on the locked dev set. Silver messages had a loss weight of 0.3 relative to gold; other settings are in the Supplementary Methods.

### Self-training rounds and task-based evaluation

Round 0 is the Stage A variant chosen on dev (A3), trained on the training gold. Each of two rounds then:

1. **Extracts.** The teacher labels the silver pool, the unlabelled messages of training residents, and each span gets an assertion status from a rule-based ConText-style tagger.^30^ The round 1 teacher is A3; the round 2 teacher is round 1’s seed-42 model.
2. **Filters.** A message enters the silver set only if the teacher predicted at least one span and every span has confidence of at least 0.90, is affirmed, and after normalization matches a term of the same M; other messages are dropped whole. In round 1 the terms are the lexicon’s. In round 2 they also include the concept table of ontology v0.1: each concept’s label, synonyms and mentions of up to four words.
3. **Audits** a random sample of 100 kept spans to estimate silver precision.
4. **Retrains.** In round 2, Stage A is rerun from BioClinicalBERT with the lexicon grown by v0.1’s terms. Stage B is then trained per seed on silver plus training gold.

Ontology v0.1 was built once, between the two rounds, from the round 1 teacher’s predictions (see Ontology design and workflow). Round 2 was trained twice: with all 867 training gold messages, and with 287 of them (a third) withheld to test how far silver can stand in for gold. Round 2 silver came from the residents whose gold remained in training. In separate round 1 runs, we also compared lexicon filtering with an arm in which every candidate term joined the lexicon unreviewed (autolex).

To evaluate the ontology through the task, and to find which part of round 2 produced its gain, we trained three comparison models, each with all training gold and three seeds: A3’s round 1 predictions filtered with lexicon plus v0.1 (A3 Stage A), the same silver with round 2’s Stage A, and the round 1 teacher’s predictions filtered with the lexicon only (round 2 Stage A). Each differs from a reported model in one component. The primary task-based contrast is the last of these against round 2 with full gold: same teacher, gold and Stage A, with and without v0.1 in the filter. The A3 contrast tests whether the filter’s effect depends on the teacher.

### Evaluation

#### Ontology, direct measures

We report the gate measures against their targets (audited term-to-concept accuracy, unresolved share and meta-type agreement), reviewer agreement at each gate, reasoner consistency, OBO-style errors, definition coverage and the competency questions answered.

#### Ontology, task-based measure

The change in locked-test strict micro F1 when v0.1’s concepts join the silver filter, with teacher, gold and Stage A held fixed.

#### Encoder

The primary outcome is span-level strict micro F1 on the locked test set, with partial-match F1 and per-M F1, 95% bootstrap confidence intervals (1,000 resamples of messages)^31^ and the mean and SD over three seeds. Strict matches need identical offsets and M; partial matches need overlap, matched one to one. Every final model was scored once on the locked test; the locked dev set was used for checkpoint selection and model choice. We also report per-facility test F1 for round 0.

## RESULTS

### Ontology v0.1: direct evaluation

Ontology v0.1 held 768 concepts and 202 relations (102 addresses, 68 contributesToRiskOf, 18 affects, 7 influencesManagementOf and 7 constrains; 42 from MED-RT, 160 from the relation-typing agent). It was consistent under HermiT with no unsatisfiable classes, had no OBO-style errors and returned answers to all 14 competency questions (Table 2). Drugs (246), cognitive findings (154) and mood or behaviour findings (100) made up 65% of concepts. After reasoning, the 4M view held 280 Medication, 294 Mentation, 115 Mobility and 90 What Matters concepts (Figure 4).

**Figure 4.**
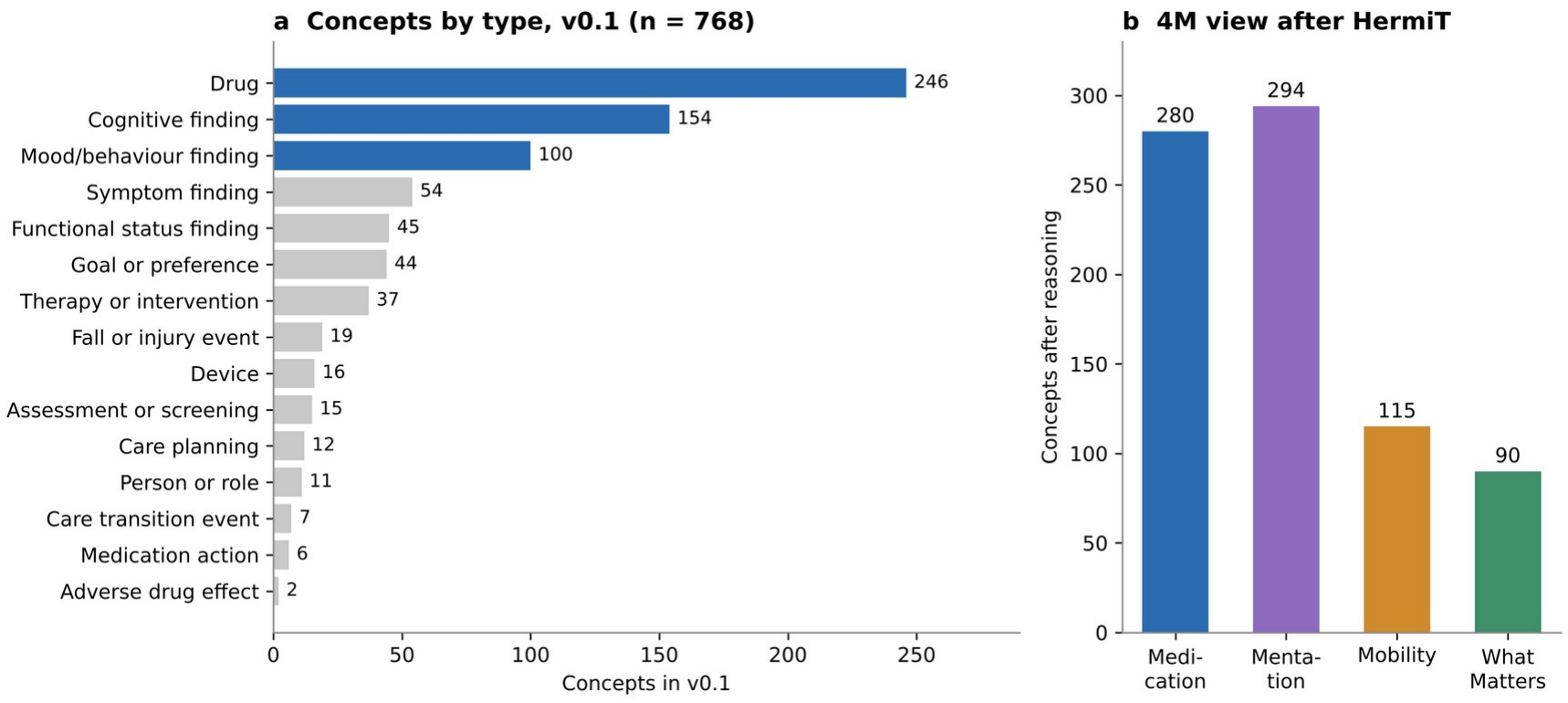
Composition of ontology v0.1. (a) Concepts by backbone type. (b) Concepts in each 4M view class after HermiT classification; a concept can belong to more than one M.

The quality gates showed a different picture. Audited term-to-concept accuracy was 0.71 (129 mappings audited) against a target of 0.90, and 26% of terms were unresolved against a target below 20%. The hierarchy was shallow: 467 concepts (61%) sat directly under their type, 237 kept their seed taxonomy parent and 64 were newly placed. The two LLM reviewers agreed on 60% of first-gate decisions and 34% of structural decisions, although their meta-type agreement was high (κ 0.87).

**Table 2.**
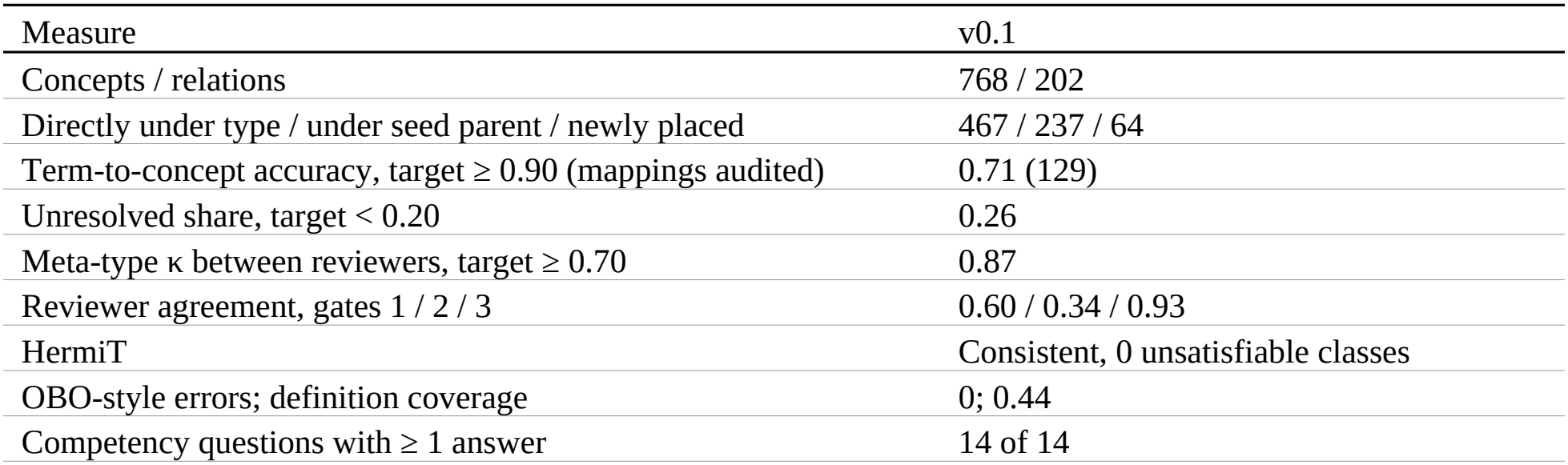
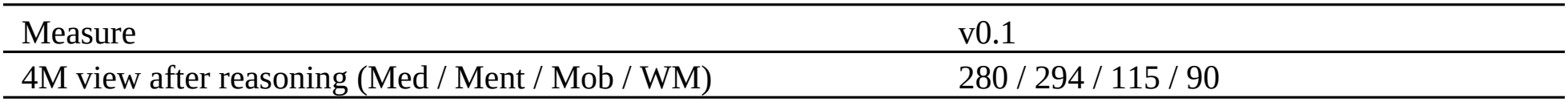
Ontology v0.1. Accuracy and unresolved share were judged by the LLM reviewers; κ is agreement between the two LLM reviewers.

| Measure | v0.1 |
|---|---|
| Concepts / relations | 768 / 202 |
| Directly under type / under seed parent / newly placed | 467 / 237 / 64 |
| Term-to-concept accuracy, target ≥ 0.90 (mappings audited) | 0.71 (129) |
| Unresolved share, target < 0.20 | 0.26 |
| Meta-type κ between reviewers, target ≥ 0.70 | 0.87 |
| Reviewer agreement, gates 1 / 2 / 3 | 0.60 / 0.34 / 0.93 |
| HermiT | Consistent, 0 unsatisfiable classes |
| OBO-style errors; definition coverage | 0; 0.44 |
| Competency questions with ≥ 1 answer | 14 of 14 |
| Measure | v0.1 |
| 4M view after reasoning (Med / Ment / Mob / WM) | 280 / 294 / 115 / 90 |

### Domain-adaptive pretraining

Lexicon span masking gave the best dev F1 (Figure 5). A3 (seed plus gold terms) reached a strict micro F1 of 0.555 ± 0.023 over three seeds, against 0.480 without Stage A. A3 was chosen for round 0 on dev before the test set was scored. On test, the order of the lexicon variants changed: A4 scored 0.533 ± 0.019 and A3 0.506 ± 0.004, mostly because of Medication (0.664 vs 0.620). With 64 dev spans, the dev set cannot separate the lexicon variants, and we keep A3 as pre-specified.

**Figure 5.**
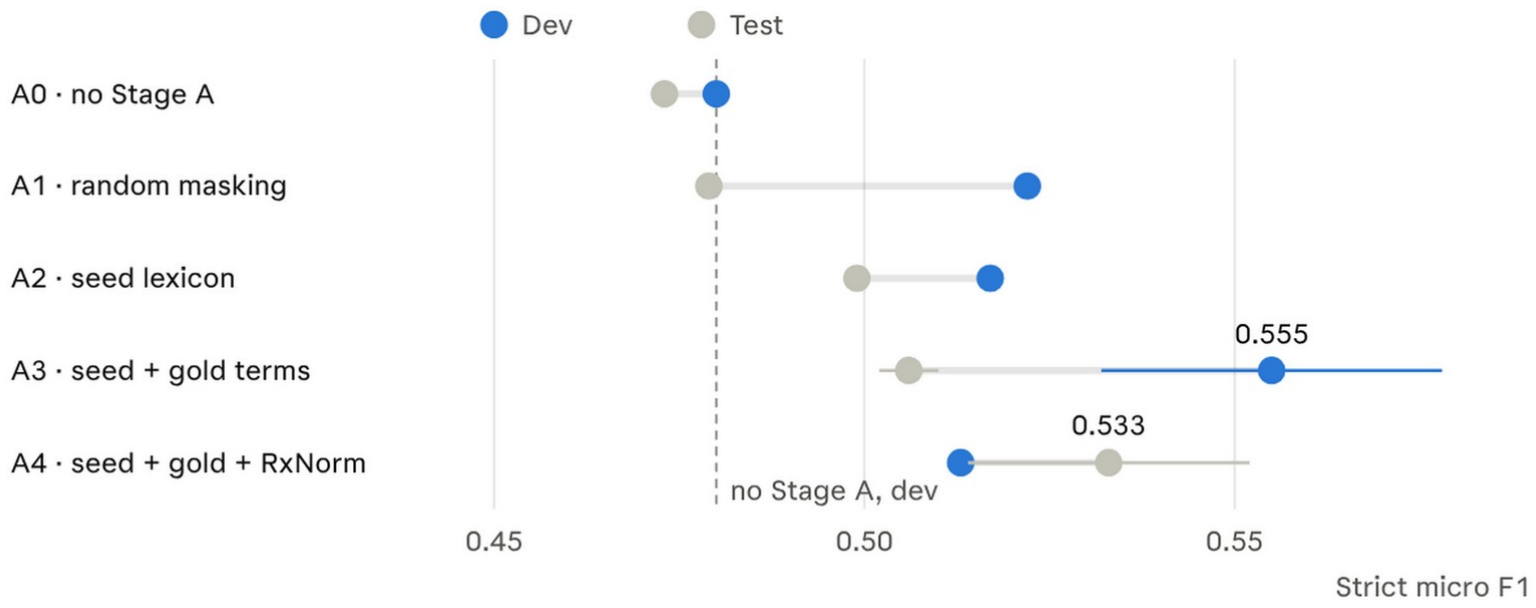
Stage A ablation. Strict micro F1 on the locked development (64 spans) and test (141 spans) sets for five pretraining variants, mean of three seeds; whiskers show ±1 SD where reported. The dashed line marks the model without Stage A on the development set.

Per-facility test F1 for A3 was 0.508, 0.535 and 0.493 at the three largest facilities (133, 44 and 17 test messages); four small facilities (15 messages) were pooled.

### Self-training rounds

In separate round 1 runs, adding every candidate term to the lexicon without review (autolex) quadrupled Medication silver (399 to 1,600 spans) and lowered development strict F1 (0.554 ± 0.009 vs 0.571 ± 0.018 with lexicon filtering). Silver grew from 1,268 spans in round 1 to 2,626 in round 2, when v0.1’s 1,415 terms joined the filter; spans rejected for lacking a matching term fell from 8,345 to 3,817 (Figure 6b). Audited silver precision rose from 0.77 to 0.82; Medication silver was 0.96–0.98 precise and What Matters 0.61–0.63. On the locked dev set (Table 3), no round exceeded round 0 by more than the variation between seeds (0.555–0.568 strict F1).

**Table 3.** Encoder performance on the locked development set by round (93 messages, 64 spans; mean of three seeds, ± SD for micro F1). Per-M cells give strict / partial F1. Silver precision was audited on 100 spans per round by the first LLM reviewer. Abbreviations as in Table 1.

| Round (silver filter) | Training data | Silver precision | Strict micro F1 | Partial micro F1 | Med | Ment | Mob | WM |
|---|---|---|---|---|---|---|---|---|
| 0 (A3, none) | 867 gold | – | 0.555 ± 0.023 | 0.746 ± 0.010 | 0.694 / 0.906 | 0.529 / 0.652 | 0.231 / 0.462 | 0.480 / 0.640 |
| 1 (lexicon) | 867 gold + 1,268 silver | 0.77 | 0.564 ± 0.025 | 0.721 ± 0.009 | 0.735 / 0.892 | 0.559 / 0.596 | 0.131 / 0.392 | 0.465 / 0.634 |
| 2 (lexicon + v0.1) | 580 gold + 2,626 silver | 0.82 | 0.555 ± 0.020 | 0.732 ± 0.010 | 0.712 / 0.896 | 0.600 / 0.600 | 0.000 / 0.400 | 0.519 / 0.667 |
| 2 (lexicon + v0.1), full gold | 867 gold + 2,626 silver | 0.82 | 0.568 ± 0.011 | 0.730 ± 0.015 | 0.703 / 0.905 | 0.613 / 0.613 | 0.128 / 0.383 | 0.519 / 0.642 |

### Locked test and task-based evaluation of the ontology

Table 4 and Figure 6a give the locked test results, scored once for every final model. Lexicon masking raised strict F1 from 0.473 (A0) to 0.506 (A3). Self-training raised it to 0.548 after round 1 and 0.584 ± 0.007 after round 2 with all training gold, 0.078 above A3. With a third of the gold withheld, round 2 reached 0.571. Round 2 improved every M over A3 (Medication 0.736 vs 0.620, Mentation 0.570 vs 0.466, Mobility 0.353 vs 0.294, What Matters 0.547 vs 0.515). Partial F1 varied less (0.689–0.740), so the gains lay mainly in exact boundaries. With 141 test spans, single-seed bootstrap intervals overlap (A3 0.41–0.61; round 2 0.47–0.68), so the differences are suggestive rather than conclusive.

**Figure 6.**
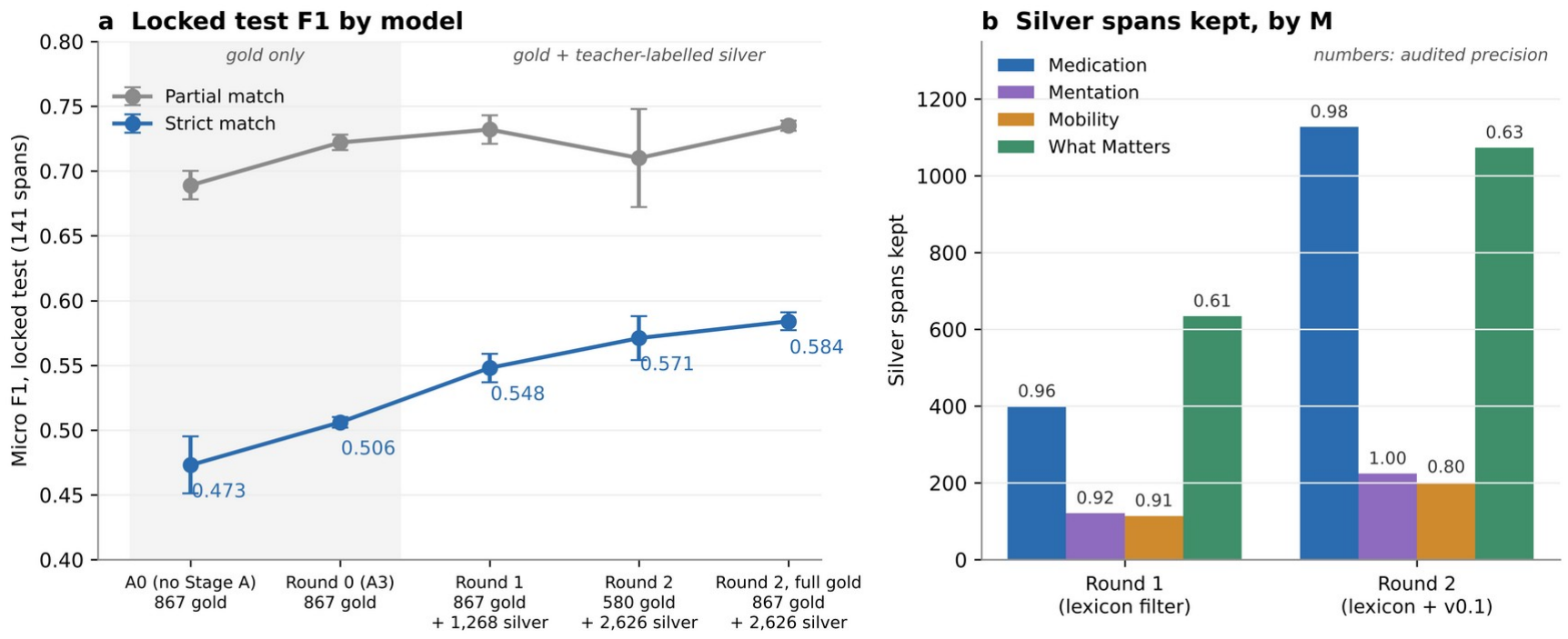
Self-training results. (a) Strict and partial micro F1 on the locked test set by model, mean ± SD over three seeds, with the training data of each model; round 0 is A3 trained on gold only. (b) Silver spans kept per M in rounds 1 and 2; numbers above the bars are audited precision per M (100 spans per round, judged by the first large language model reviewer).

The comparison models located the round 2 gain (Table 4, lower part). With A3 as teacher, filtering with lexicon plus v0.1 kept 2,387 silver spans instead of 1,268 and scored 0.544, against 0.548 for the lexicon alone. Starting Stage B from round 2’s Stage A, which was pretrained with v0.1’s terms, gave 0.526 ± 0.049. With round 2’s Stage A and the v0.1 filter fixed, replacing the A3 teacher with the round 1 teacher raised strict F1 from 0.526 to 0.584. With the round 1 teacher, however, the v0.1 filter mattered, which is the task-based evaluation of the ontology: filtering the same predictions with the lexicon alone kept 1,669 silver spans instead of 2,626 and scored 0.562 ± 0.016, against 0.584 ± 0.007 with v0.1, with gains in every M. On the locked dev set the two did not differ (0.569 vs 0.568).

**Table 4.**
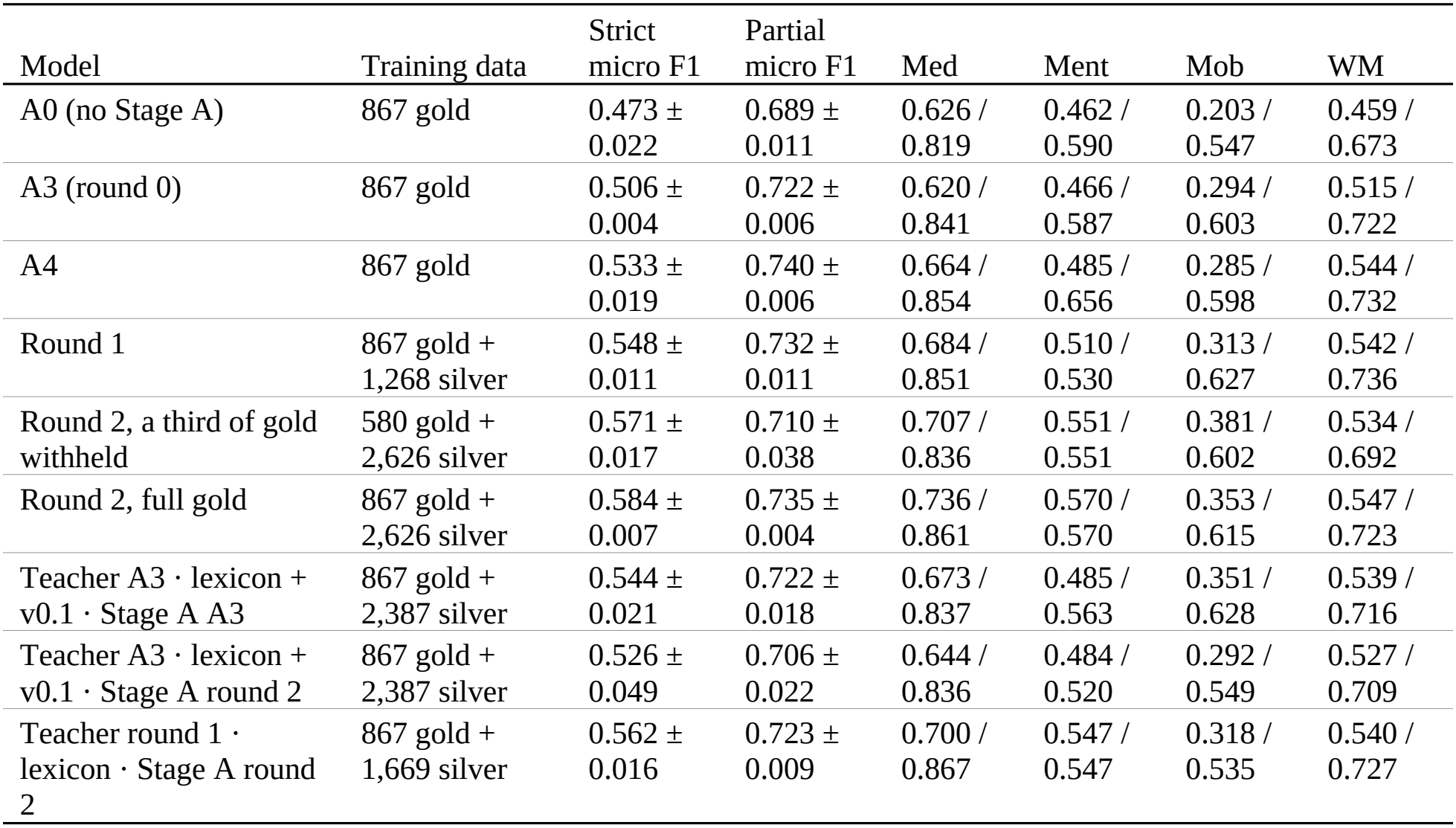
Locked test results (209 messages, 141 spans), scored once; mean ± SD over three seeds. Per-M cells give strict / partial F1. Lower part: comparison models, each with all 867 training gold messages; teacher, silver filter and Stage A as listed. Abbreviations as in Table 1.

| Model | Training data | Strict micro F1 | Partial micro F1 | Med | Ment | Mob | WM |
|---|---|---|---|---|---|---|---|
| A0 (no Stage A) | 867 gold | 0.473 ± 0.022 | 0.689 ± 0.011 | 0.626 / 0.819 | 0.462 / 0.590 | 0.203 / 0.547 | 0.459 / 0.673 |
| A3 (round 0) | 867 gold | 0.506 ± 0.004 | 0.722 ± 0.006 | 0.620 / 0.841 | 0.466 / 0.587 | 0.294 / 0.603 | 0.515 / 0.722 |
| A4 | 867 gold | 0.533 ± 0.019 | 0.740 ± 0.006 | 0.664 / 0.854 | 0.485 / 0.656 | 0.285 / 0.598 | 0.544 / 0.732 |
| Round 1 | 867 gold + 1,268 silver | 0.548 ± 0.011 | 0.732 ± 0.011 | 0.684 / 0.851 | 0.510 / 0.530 | 0.313 / 0.627 | 0.542 / 0.736 |
| Round 2, a third of gold withheld | 580 gold + 2,626 silver | 0.571 ± 0.017 | 0.710 ± 0.038 | 0.707 / 0.836 | 0.551 / 0.551 | 0.381 / 0.602 | 0.534 / 0.692 |
| Round 2, full gold | 867 gold + 2,626 silver | 0.584 ± 0.007 | 0.735 ± 0.004 | 0.736 / 0.861 | 0.570 / 0.570 | 0.353 / 0.615 | 0.547 / 0.723 |
| Teacher A3 · lexicon + v0.1 · Stage A A3 | 867 gold + 2,387 silver | 0.544 ± 0.021 | 0.722 ± 0.018 | 0.673 / 0.837 | 0.485 / 0.563 | 0.351 / 0.628 | 0.539 / 0.716 |
| Teacher A3 · lexicon + v0.1 · Stage A round 2 | 867 gold + 2,387 silver | 0.526 ± 0.049 | 0.706 ± 0.022 | 0.644 / 0.836 | 0.484 / 0.520 | 0.292 / 0.549 | 0.527 / 0.709 |
| Teacher round 1 · lexicon · Stage A round 2 | 867 gold + 1,669 silver | 0.562 ± 0.016 | 0.723 ± 0.009 | 0.700 / 0.867 | 0.547 / 0.547 | 0.318 / 0.535 | 0.540 / 0.727 |

## DISCUSSION

An agentic, gated workflow built a 4M ontology from care-team messages that was logically consistent and aligned to standard terminologies, but whose mappings and hierarchy fell short of our targets under LLM review. In a task-based evaluation, its concepts still improved the encoder that supplied its terms: as a silver filter they added 0.022 strict F1 over the lexicon once the teacher had improved, though not with the initial teacher, and as pretraining terms they did not help. Two self-training rounds raised strict F1 on held-out residents from 0.506 to 0.584 without new annotation, mostly through the better teacher.

### The ontology helps once the teacher is good

With A3 as teacher, the v0.1 filter admitted 1.9 times as much silver as the lexicon at similar F1 (0.544 vs 0.548). With the round 1 teacher it admitted 1.6 times as much and raised strict F1 from 0.562 to 0.584, with gains in every M. A plausible reading is that more silver helps only when the teacher’s spans are reliable enough; unreviewed lexicon growth (autolex), by contrast, lowered F1. The difference rests on three seeds and was not visible on the 64-span development set, so we treat it as suggestive. What Matters, phrased freely and poorly covered by terminology, kept the least precise silver (about 0.6).

### What the task tests

The silver filter uses only the ontology’s term layer: concept labels, synonyms and short mentions. The task-based gain therefore shows that agent-grounded terms widened reliable silver without lowering its audited precision (0.77 in round 1, 0.82 in round 2), although 29% of audited mappings were judged wrong; a wrong mapping can still add a correct surface form of the right M. It says nothing about the hierarchy or the relations, which the encoder never uses and which were tested only by the reasoner and the competency questions. An ontology meant for both reuse and extraction needs both kinds of measure.

### Iteration carried most of the encoder gain

With filter and pretraining fixed, the round 1 teacher gave 0.584 where A3 gave 0.526: a better teacher yields silver with fewer missed and misbounded spans. The gain lay in strict rather than partial F1, consistent with silver that keeps the teacher’s boundaries and favours short, term-matching spans without dose or route words. The 64-span development set could not separate the rounds, as expected; the locked test was the pre-specified outcome.

### Logical checks are not quality checks

Ontology v0.1 passed the reasoner, the OBO-style checks and the competency questions, yet only 71% of audited mappings were judged correct and 61% of concepts had no parent below their type. A competency question counted as answered when it returned any row. Release gates for agent-built ontologies should block on audited accuracy and placement, not only on consistency.

### LLM reviewers

The two reviewers agreed well on meta-types (κ 0.87) but on only 34% of structural decisions and 60% of first-gate mapping decisions. Because a placement stood only when both accepted it, their disagreement left most concepts directly under their type. Meta-typing is a closed choice among 15 labels; placement requires judging a hierarchy, which the two small local models did not do consistently. This is where expert time adds the most.

### Silver partly replaces gold

Withholding a third of the training gold cost 0.013 strict F1 (0.571 vs 0.584), and the round 2 model without that gold still exceeded every gold-only model.

### Sparse domains

Mobility remained the weakest M, although round 2 exceeded A3 on the locked test (0.353 vs 0.294 strict). In single-label silver, a Mobility mention the teacher missed becomes a negative example; per-M partial labels are the direct test.

### Future work

An ontology-grounded LLM could label the unlabelled pool once, offline, choosing only concepts from the released ontology; an encoder trained on that silver would keep encoder speed in deployment. Expert review of v0.1 at the mapping and structure gates, followed by a repeat of the task-based evaluation, would show how much of the shortfall in direct measures matters for extraction.

### Limitations

- The locked test is small (209 messages, 141 spans, 29 of them Mobility), and single-seed bootstrap intervals overlap. The development set (64 spans) was too small to select among rounds.
- We ran two self-training rounds; whether further rounds keep improving the teacher is untested.
- Gold comes from 47 linked residents, and the top eight contribute about 59% of messages.
- LLMs stood in for experts at every gate and in the silver audit, so the reported accuracy and precision are LLM judgments; no domain expert has yet reviewed the ontology.
- The task-based evaluation exercises only the ontology’s term layer and rests on three seeds and 141 test spans.
- The mapping-accuracy and unresolved-share gates did not block release, so a concept table below target fed round 2.
- The seed taxonomy was not revised by experts and was not built from message language.
- Assertion status comes from a rule-based tagger and has not been evaluated against expert labels; temporality is not tagged.
- Data come from one messaging platform in one region, and the 14 competency questions are preliminary.

## CONCLUSION

An agentic, gated workflow can build an OWL 2 ontology of the 4Ms from nursing-home care-team messages, using terms that an entity recognition encoder extracts. Judged directly, the ontology was consistent and grounded in standard terminologies, but its mappings and hierarchy fell short under LLM review. Judged through the task, its concepts improved the encoder’s self-training once the teacher was reliable, as part of a 0.078 strict F1 gain without new annotation. Expert review at the mapping and structure gates is the next step.

## ACKNOWLEDGMENTS

We thank the care teams of the participating nursing homes and the clinical experts who annotated the gold standard. Claude (Anthropic) assisted with drafting and editing the manuscript and with software development; the authors reviewed all output and take full responsibility for the content. The large language models that are components of the method are described in Materials and Methods.

## AUTHOR CONTRIBUTIONS

PA: conceptualization, methodology, software, formal analysis, investigation, data curation, visualization, writing – original draft. MP: conceptualization, methodology, supervision, writing – review and editing. KRP: resources, data curation, funding acquisition, writing – review and editing. All authors approved the final manuscript.

## ETHICS STATEMENT

The University of Missouri Institutional Review Board approved the study (protocol #2009109). The study used existing care-team messages and expert annotations; no message text is reproduced in this manuscript.

## DATA AVAILABILITY

The care-team messages contain protected health information and cannot be shared publicly under the terms of the institutional review board approval and data use agreement. The code, configuration files and the released ontology (v0.1, without resident-level evidence) are available from the corresponding author on reasonable request.

