## Supplementary Material for "Identifying and representing the Age-Friendly 4Ms in nursing home care-team messages with agentic ontology engineering and self-trained entity recognition"


#### Supplementary Methods

This section gives the settings used in this study, with test and development shares of 0.25 and 0.15.

**Gold linkage.** Of the 1,169 gold messages, 869 were linked to the current message export (860 by message ID, 1 by ID suffix and 8 by exact text). The remaining 300 could not be linked and were used for training only; 17 ambiguous text matches were left unlinked.

**Text preparation and leakage controls.** Resident first and last names in message text were replaced with a placeholder, and hindsight phrases were removed from survey notes. Test texts of three or more words were removed from every unlabelled corpus by message ID, exact normalized text and token-set Jaccard similarity of 0.90 or more, and a test message was never used as thread context. Folds were chosen from 25 shuffles of StratifiedGroupKFold by closeness to the target message share and per-M span share, with a penalty for folds of fewer than three residents. The silver pool held only linked messages from training residents; for round 2 it also excluded the residents whose gold was withheld.

**Stage A.** Of the non-special tokens in each sequence, 15% were masked: up to half of this budget as whole 4M lexicon spans and the rest as random non-lexicon spans and single tokens, with BERT’s 80/10/10 replacement rule. A span-domain head (two-layer MLP) predicted the M of each masked lexicon span, or none for two random non-lexicon spans per text, and the loss was the masked-language-model loss plus 0.5 times the span loss. Training ran for 3 epochs (batch 16, learning rate 5e-5, weight decay 0.01, 6% warmup, gradient clipping 1.0). A1 used random masking without the span head. Harvested terms were normalized training gold span texts that occurred at least twice in training messages and whose term precision (the share of their occurrences that overlap a gold span of that M) reached a cutoff chosen on dev from 0.3 to 0.9. The test split was never read.

**Stage B.** Inputs were truncated to 512 tokens. LoRA adapters had rank 8, alpha 16 and dropout 0.05. Each M’s loss was weighted by (largest M count / M count)^0.5, and silver messages had weight 0.3. Training ran for up to 10 epochs (batch 16; learning rates 3e-5 for the encoder, 3e-4 for LoRA and 1e-3 for the heads; weight decay 0.01; 10% warmup; clipping 1.0), with early stopping on locked-dev strict micro F1 (patience 3).

**Withheld gold in round 2.** Half of the training residents (and, separately, half of the unlinked gold messages) were withheld in one seeded order, leaving 580 gold messages in training. Withheld gold was not used for training or for evaluation in this paper.

**Silver construction.** The teacher was A3 in round 1 and the seed-42 model of round 1 in round 2. Assertion status came from a rule-based ConText-style tagger: triggers were searched in the same sentence up to six words before and three words after the span, a scope terminator such as “but” blocked a trigger, and the first match in the order other person, negated, hypothetical, uncertain, affirmed was used. A message entered silver only if it had at least one predicted span and every span had confidence of at least 0.90, was affirmed, and had normalized text equal to a lexicon or concept-table term of the same M. Messages with no predicted span were not used. The concept table holds each released concept’s label, its exact, related and hidden synonyms, and its mentions of up to four words, once per 4M domain. In round 2, Stage A was rerun from BioClinicalBERT on the same corpus with the lexicon grown by v0.1’s terms before Stage B. The silver audit sampled 100 kept spans per round; precision is the first reviewer’s judgement, and agreement with the second reviewer is reported.

**Comparison models.** All three used all 867 training gold messages and seeds 42–44, and were scored once on the locked dev and test sets. (1) A3’s round 1 predictions re-filtered with lexicon plus v0.1, Stage A from A3 (differs from round 1 only in the filter). (2) The same silver, Stage A from round 2 (differs from (1) only in v0.1’s terms in pretraining). (3) The round 1 teacher’s predictions on the round 2 pool, filtered with the lexicon only, Stage A from round 2 (differs from round 2 with full gold only in the filter).

**Concept inventory.** The inventory keeps one concept per UMLS concept unique identifier (CUI) and per label within a type. Surface forms are stored as exact, hidden or related synonyms, and mentions are kept in the term map.

**Ontology inputs and gate 1.** The ontology took the seed taxonomy’s 392 classes and up to 200 span texts that the round 1 teacher predicted with confidence of at least 0.90, at least twice, and that matched no known term. The retriever returned up to 5 candidates from the seed taxonomy and 8 from UMLS. A grounding whose concept strings did not reach a lexical similarity of 0.60 with the term went to review. Grounded mappings with confidence of 0.85 or above were accepted except for a random audit of 20% (at least 30). Mappings below 0.85, ambiguous and no-fit mappings went to review, as did the meta-types of What Matters terms, meta-types with confidence below 0.80 and meta-types that disagreed with the type implied by the concept’s UMLS semantic type. A random 20% of noise decisions was audited. Term-to-concept accuracy is the share of audited high-confidence mappings judged correct.

**Structure and gate 2.** Concepts were embedded with SapBERT (CLS vector). Clusters were the largest subtrees of an average-linkage tree (cosine distance) with merge distance of at most 0.30 and at most 12 concepts. The proposer saw up to 25 candidate parents per concept, and the critic judged placements and groups in batches of 15 for up to two revision rounds; a concept still rejected went directly under its type. Cross-type links were dropped before placement and cycles were prevented, and the structural checker warned on depth above 8 and on parents with more than 40 children. Gate 2 reviewed critic-unresolved placements, structural errors, every new grouping class, a 20% audit of accepted is-a links (at least 30), every agent relation below confidence 0.90 and a 20% audit of the others.

**Relations.** MED-RT relations from the local UMLS mapped may treat and may prevent (and their inverses) to addresses, and induces to contributesToRiskOf. Agent candidates were concept pairs co-mentioned at least twice, in the same message or for the same resident within three days, ranked by pointwise mutual information. The top 300 pairs were typed by the agent, subject to the domain and range restrictions and the excluded type pairs.

**LLM settings.** The agents (mapper, meta-type, group naming, proposer, critic and relation typing) ran on qwen3:14b through a local Ollama server with temperature 0, seed 42 and a context of 8,192 tokens. The reviewers were gemma3:12b and llama3.1:8b, also at temperature 0. Every response was cached by a hash of the model and prompt, so reruns give the same answers, and no message text left the local machine.

**Evaluation.** Spans were compared per M. A strict match needs identical character offsets; a partial match needs any overlap, with each gold span matched at most once. Micro F1 pools the four Ms. Confidence intervals come from 1,000 bootstrap resamples of messages.

### Supplementary Table S1

**Supplementary Table S1.** The 14 preliminary competency questions. Each question was written as a SPARQL query over the released ontology (Ontology) or over the local resident-level evidence graph (Evidence graph), which is never released. A question counted as answered when its query returned at least one row; ontology v0.1 answered all 14.

| ID | Competency question | Queried graph |
| --- | --- | --- |
| Q1 | Which 4M domains are documented for each older adult, and which are missing? | Evidence graph |
| Q2 | Which specific findings fall under each domain? | Ontology |
| Q3 | Is the older adult on any high-risk medications, and have they changed recently? | Evidence graph |
| Q4 | Which SNOMED CT, RxNorm or other standard concept does each finding map to? | Ontology |
| Q5 | Which medications are known to affect mentation or mobility? | Ontology |
| Q6 | Which mentation findings change how mobility is assessed or managed? | Ontology |
| Q7 | How does what matters to the older adult limit or set priorities for medication and mobility decisions? | Ontology |
| Q8 | Which interventions address more than one M at the same time? | Ontology |
| Q9 | Which source text supports this assertion, and who wrote it? | Evidence graph |
| Q10 | Is the finding affirmed, negated, uncertain, or about someone else? | Evidence graph |
| Q11 | Which concepts represent decline in mobility? | Ontology |
| Q12 | Which drugs or drug classes are associated with fall risk? | Ontology |
| Q13 | Which concepts express hospitalization or care-setting preferences, including unclear ones? | Ontology |
| Q14 | Which mentation findings can follow a medication change? | Ontology |
